# Sex-Specific Cognitive Vulnerability to Vascular Pathology in Parkinson’s Disease

**DOI:** 10.64898/2026.12.23.26371369

**Authors:** Roqaie Moqadam, Houman Azizi, Alain Dagher, the CCNA, the CIMA-Q, Mahsa Dadar, Yashar Zeighami

## Abstract

**INTRODUCTION:** White matter hyperintensities (WMH) may contribute to cognitive heterogeneity in Parkinson’s disease (PD). However, whether diagnosis-dependent sex differences in WMH burden correspond to differences in WMH-associated cognitive vulnerability remains unclear.

**METHODS:** Imaging and cognition data were obtained from four observational cohorts, the Canadian Consortium on Neurodegeneration in Aging (CCNA), the Consortium for the Early Identification of Alzheimer’s Disease-Quebec (CIMA-Q), the Quebec Parkinson Network (QPN), and the Parkinson’s Precision Medicine Initiative (PPMI). 1,728 and 619 participants had T1- and fluid-attenuated inversion recovery (FLAIR)-derived WMH measurements, respectively. Linear regression models examined diagnostic group differences in WMH burden and WMH-cognition associations, and whether these differences varied by sex. The results were corrected for multiple comparisons using false discovery rate or Holm methods, as appropriate.

**RESULTS:** While greater total and regional WMH burden was observed in individuals with PD in FLAIR-derived analyses (all adjusted p < 0.05), diagnosis:sex interactions were not statistically significant. WMH burden showed more negative associations with global cognition and executive function in PD than in control participants (all adjusted p < 0.002). Males with PD exhibited the most negative associations between WMH burden and executive function performance, with significant WMH:diagnosis:sex interactions (both adjusted p < 0.001), and consistent frontal lobe involvement.

**DISCUSSION:** Differences in WMH burden and WMH-associated cognitive vulnerability may represent distinct dimensions of heterogeneity in PD. Despite nonsignificant diagnosis:sex interactions in WMH burden, sex-dependent WMH–executive associations emerged in PD, highlighting the distinction between lesion burden and WMH-associated cognitive vulnerability.

**Research in Context:** *Systematic review:* The authors reviewed the literature on white matter hyperintensities (WMH), cognitive impairment, and sex differences in Parkinson’s disease (PD). Although WMH burden has been associated with cognitive impairment in PD, whether diagnosis-dependent sex differences in WMH burden correspond to differences in WMH-associated cognitive vulnerability remains unclear.

*Interpretation:* Diagnostic group differences in WMH burden did not significantly vary by sex. However, males with PD exhibited the most negative estimated associations between WMH burden and executive-related cognitive performance, with consistent involvement of total and bilateral frontal WMH. These findings suggest that WMH burden and WMH-associated cognitive vulnerability represent distinct dimensions of cognitive heterogeneity in PD.

*Future directions:* Longitudinal and multimodal studies incorporating vascular risk factors, neurodegenerative markers, and clinical characteristics are needed to characterize the mechanisms underlying diagnosis-dependent sex differences in WMH-associated cognitive vulnerability.

**Highlights:**

- FLAIR-derived WMH burden was greater in PD than in control.
- No diagnosis-by-sex interactions in WMH burden reached significance.
- WMH–cognition associations were more negative in PD than in controls.
- Males with PD exhibited the most negative slopes in WMH-executive associations.
- Interactions were consistently observed across modalities for frontal lobe WMHs.

## Introduction

Cerebrovascular pathology is an important contributor to cognitive impairment and dementia, both independently and in combination with neurodegenerative pathologies [1]. Cognitive impairment is a common non-motor manifestation of Parkinson’s disease (PD), contributing to functional disability and reduced quality of life [2]. The clinical presentation of cognitive impairment in PD is heterogeneous, encompassing deficits across multiple cognitive domains. Its progression also varies among individuals, with some developing dementia early in the disease course [2]. Although neurodegenerative processes have been linked to cognitive impairment in PD, concomitant cerebrovascular pathology may also contribute to individual differences in cognitive performance and subsequent disease progression [2–4].

White matter hyperintensities (WMH), identified on magnetic resonance imaging (MRI), are established neuroimaging markers of cerebral small vessel disease and presumed to be of vascular origin [5,6]. Greater WMH burden has been associated with cognitive impairment, cognitive decline, and dementia, particularly with poorer processing speed and executive function [7]. In early PD, vascular risk factors have been associated with greater total and regional WMH burden [8]. However, evidence regarding differences in WMH burden between individuals with and without PD remains inconsistent across studies and meta-analyses [9,10].

Beyond differences in lesion burden, the cognitive implications of WMH may also vary according to diagnosis. Greater WMH burden has been associated with poorer global cognition, executive function, and attention in PD [11,12]. While some studies have reported no significant associations between WMH burden and cognitive impairment or subsequent cognitive decline in early PD [13,14], others have linked baseline WMH burden to subsequent cognitive decline [3,15]. In particular, greater baseline WMH burden has been associated with more pronounced subsequent cognitive decline in individuals with PD compared with controls [3]. These observations raise the question of whether the cognitive implications of WMH burden differ between individuals with and without PD across different cognitive domains.

The anatomical distribution of WMH may also influence their cognitive correlates through the involvement of different white matter pathways and distributed cognitive networks [12,16]. Regional differences in WMH distribution have been reported across neurodegenerative populations, including individuals with PD [17], with regional WMH burden being associated with domain-specific cognitive performance in PD [12,18,19]. Examining both total and regional WMH burden may therefore help better characterize the anatomical patterns of WMH associated cognitive impairment overall and within specific cognitive domains, although regional burden may partly reflect overall lesion burden.

Sex represents another important dimension of cognitive heterogeneity in PD [20–23]. Males with PD exhibit poorer performance on selected executive and processing speed measures compared with females [21]. Male sex has also been associated with increased risk of progression to cognitive impairment [24,25], although evidence regarding sex-dependent cognitive trajectories remains inconsistent [22,23]. In a recent nine-year longitudinal study, diagnosis-dependent sex differences in semantic fluency and processing speed were primarily driven by faster decline among males with PD relative to the corresponding sex differences in individuals without PD [20]. These observations suggest that sex-related cognitive vulnerability in PD may be domain-dependent. Sex differences in WMH burden have also been documented in aging populations [26,27]. However, whether diagnosis-dependent sex differences in WMH burden correspond to differences in WMH-associated cognitive vulnerability in PD remains incompletely characterized.

In the present multicohort study, we aimed to characterize the potential contribution of cerebrovascular pathology to cognitive heterogeneity in PD. Using harmonized T1-derived and FLAIR-derived WMH measurements, We investigated whether total and regional WMH volumes and their associations with cognition differed according to PD diagnosis and whether these relationships varied between sexes.

## 2. Methods

### 2.1 Study population

MRI, demographic, and cognitive data were obtained from four observational cohorts, including the Canadian Consortium on Neurodegeneration in Aging (CCNA) [28], the Consortium for the Early Identification of Alzheimer’s Disease Quebec (CIMA-Q) [29], the Quebec Parkinson Network (QPN) [30], and the Parkinson’s Precision Medicine Initiative (PPMI) [31]. Participants with PD and cognitively unimpaired healthy controls (HC) were included to examine diagnostic differences in WMH burden and associations between WMH burden and cognitive performance, as well as whether these differences varied by sex.

The CCNA subset was obtained from the Comprehensive Assessment of Neurodegeneration and Dementia (COMPASS-ND) study, a Canadian multicentre observational study designed to characterize clinical, cognitive, and neuroimaging features of aging and neurodegenerative disorders. Individuals with PD, with and without mild cognitive impairment (MCI), were included in the PD group, while cognitively intact individuals were included in the HC group. The QPN is a research network providing clinical and neuroimaging data for the investigation of motor and non-motor manifestations of PD. Both PD and HC participants from QPN were included. The CIMA-Q is a multicentre longitudinal study designed to characterize cognitive and biological changes associated with the early stages of Alzheimer disease (AD). Given the harmonized data acquisition of this cohort with both CCNA and QPN, eligible HC individuals from the CIMA-Q were included in the non-PD population (i.e., HC population). The PPMI is an international, multicentre observational study designed to identify clinical, imaging, and biological markers associated with PD and its progression. Both PD and HC participants from the PPMI were also included.

Participants within the eligible diagnostic categories that had available WMH measurements, sex, and age were included in the analyses examining differences in WMH burden. For analyses examining the association between WMH burden and cognitive performance, participants were additionally required to have education and corresponding cognitive test scores available. As such, the numbers of participants included in the cognitive analyses varied depending on the availability of the cognitive measures.

### 2.2 Cognitive assessments

The cognitive measures that were consistently available across the contributing cohorts were selected to investigate global cognitive performance, processing speed, and executive function. Global cognitive performance was assessed using the Montreal Cognitive Assessment (MoCA), a multidomain cognitive screening instrument assessing visuospatial and executive abilities, attention, language, memory, abstraction, and orientation [32]. Processing speed was assessed using the Trail Making Test Part A (TMT-A), which requires participants to connect consecutively numbered targets as quickly and accurately as possible [33]. Executive function was assessed using the Trail Making Test Part B (TMT-B), which additionally requires alternating between numbers and letters and therefore places greater demands on cognitive flexibility, working memory, and set switching [33,34]. As performance on both TMT-A and TMT-B involves visual scanning, processing speed, and visuomotor coordination, the ratio of TMT-B to TMT-A completion times (TMT-B/A) was additionally examined [34]. The ratio was calculated from the original completion times for participants with valid measurements for both tests [35]. To maintain a consistent direction across cognitive measures, standardized TMT-A, TMT-B, and TMT-B/A scores were multiplied by −1, such that higher standardized cognitive scores indicated better cognitive performance across all measures.

### 2.3 MRI acquisition and processing

T1-weighted (T1w) and available FLAIR MRIs were processed using PELICAN, an in-house, open-source image processing pipeline [36]. WMH were segmented using BISON [37], a previously validated automated tissue segmentation tool capable of identifying WMHs from both T1-weighted and FLAIR structural MRIs [38]. Visual quality control was performed to identify motion artifacts [39] as well as preprocessing and registration steps (linear and nonlinear) [40] (N= 224 exclusions). WMH segmentation were subsequently visually quality controlled, and scans that failed WMH segmentation QC (N = 66) were excluded from subsequent analyses. Total and regional WMH volumes were calculated in stereotaxic space using lobar parcellations based on the Hammers atlas [41]. Regional WMH measurements included bilateral frontal, parietal, temporal, and occipital lobes. To reduce the influence of skewed WMH distributions, total and regional WMH volumes were log-transformed.

T1-derived WMH measurements were calculated across all four cohorts, while FLAIR-derived measurements were also extracted for participants from the CCNA, CIMA-Q, and QPN. Note that the CCNA, CIMA-Q, and QPN used consistent harmonized FLAIR sequences from the Canadian Dementia Imaging Protocol (CDIP) [42], ensuring their comparability, whereas the PPMI protocol did not include comparable FLAIR images for the majority of its included participants, and was therefore excluded from the FLAIR-derived analyses.

### 2.4 Statistical analyses

Linear regression models examined i) diagnostic group differences in WMH burden and whether these differences varied by sex, and ii) WMH–cognition associations and their differences according to diagnosis and sex. Correlation analyses further examined the associations between T1- and FLAIR-derived WMH measures to verify their comparability, and all analyses were performed separately for T1- and FLAIR-derived WMH measurements. To investigate diagnosis differences in total and regional WMH burden and their dependence on sex, two linear regression models were fitted:

*1) a) **WMH** ∼ **Diagnosis** + Age + Cohort*

*1) b) **WMH** ∼ **Diagnosis:Sex** + Diagnosis + Sex + Age + Cohort*

where WMH represents total or regional standardized WMH burden. Model 1.a examined diagnostic differences in WMH burden after accounting for age and cohort. HC participants and females were used as the reference categories. The *Diagnosis:Sex* interaction in model 1.b examined whether diagnostic differences in WMH burden varied by sex. Cohort (i.e. PPMI, CCNA, CIMA-Q, or QPN) was included as a categorical covariate to account for any potential differences in measurements across cohorts.

To investigate whether associations between WMH burden and cognitive performance differed between PD and HC individuals, the following linear regression model was used:

*2)* ***Cognitive Measure*** *∼ **WMH:Diagnosis** + WMH + Diagnosis + Sex + Age + Education + Cohort*

The primary term of interest was the *WMH:Diagnosis* interaction. To determine whether sex further modified the diagnosis-dependent associations between WMH burden and cognitive performance, the following linear regression model was used:

*3)* ***Cognitive Measure*** *∼ **WMH:Diagnosis:Sex** + WMH:Diagnosis + WMH:Sex + Diagnosis:Sex + WMH + Diagnosis + Sex + Age + Education + Cohort*

The primary term of interest was the *WMH:Diagnosis:Sex* interaction, reflecting whether diagnosis-dependent differences in the associations between WMH burden and cognitive performance differed according to sex. Group-specific WMH-cognition slopes and their 95% confidence intervals were estimated from regression coefficients to characterize the direction and magnitude of the observed interactions.

Multiple comparisons were controlled separately for total and lobar WMH measurements. For WMH burden analyses, total WMH was treated as a single test, while the Benjamini–Hochberg false discovery rate (FDR) procedure was applied across the four lobar measurements [43]. For cognitive analyses, the Holm–Bonferroni procedure was applied across the four cognitive outcomes for total WMH [44], while FDR correction was applied across the 16 lobar tests. Corrections were performed independently for each regression model, imaging modality, analytical population, and cognitive outlier threshold, where applicable. Statistical significance was defined as an unadjusted p-value below 0.05 for single tests and a Holm-adjusted p-value or FDR q-value below 0.05 for multiple comparisons.

## Sensitivity analyses

To investigate whether the associations between WMH burden and cognitive performance were influenced by extreme observations, the cognitive models were repeated after excluding cognitive scores with values falling outside 4 standard deviations from the mean of the corresponding cognitive measure. Exclusions were outcome-specific and applied to standardized cognitive scores. Primary analyses retained all eligible cognitive observations, whereas sensitivity analyses (hereafter denoted as SD4) excluded extreme cognitive observations.

To examine whether differences in population composition influenced the consistency of T1- and FLAIR-derived findings, all regression models were additionally fitted in participants with eligible WMH measurements from both imaging modalities (hereafter referred to as the T1-FLAIR paired imaging population). For each WMH measurement, corresponding T1- and FLAIR-derived models were restricted to participants with available measurements in both modalities and the required covariates and cognitive scores, where applicable. Detailed sensitivity results are provided in the Supplementary Material.

## 3. Results

### 3.1. Demographic and clinical characteristics

The T1-derived WMH analyses included 1,728 participants from four cohorts, comprising 407 females and 746 males with PD and 347 HC females and 228 HC males. Corresponding analyses using FLAIR-derived WMH measurements included 619 participants from CCNA, CIMA-Q, and QPN, comprising 83 females and 173 males with PD and 263 HC females and 100 HC males. Demographic and clinical characteristics are summarized in Table 1, and cohort-specific participant distributions and cross-modality WMH correlations are presented in Supplementary Tables S1 and S2, respectively. In the 618 participants with measurements from both imaging modalities (i.e. the T1-FLAIR paired imaging population), total WMH volumes were strongly correlated (r = 0.931, p < 0.001). Demographic and clinical characteristics of the T1-FLAIR paired imaging population and outcome-specific sample sizes are provided in Table S3. In the full T1- and FLAIR-derived WMH populations, sample sizes varied according to the availability of cognitive measures and required covariates (detailed in the Supplementary Tables S4 and S5).

**Table 1.** Demographic and clinical characteristics of the included participants.

| A. T1-derived WMH population (N = 1,728) |  |  |  |  |  |
| Variable | All | HC Female | HC Male | PD Female | PD Male |
|---|---|---|---|---|---|
| N | 1,728 | 347 | 228 | 407 | 746 |
| Age (years) | 64.79 ± 9.82 | 67.56 ± 9.57 | 65.21 ± 10.84 | 63.97 ± 9.24 | 63.83 ± 9.68 |
| Education (years) | 15.83 ± 3.19 | 15.29 ± 2.79 | 16.39 ± 3.27 | 15.39 ± 3.51 | 16.15 ± 3.10 |
| MoCA | 26.92 ± 2.66 | 27.73 ± 1.76 | 27.77 ± 1.61 | 26.77 ± 2.92 | 26.37 ± 2.96 |
| TMT-A (second) | 36.76 ± 15.92 | 33.39 ± 10.59 | 32.52 ± 10.16 | 37.64 ± 15.29 | 39.89 ± 19.61 |
| TMT-B (second) | 85.29 ± 51.49 | 74.30 ± 28.61 | 70.32 ± 23.72 | 85.50 ± 47.48 | 97.45 ± 67.03 |
| TMT-B/A | 2.38 ± 0.89 | 2.30 ± 0.75 | 2.25 ± 0.63 | 2.37 ± 0.94 | 2.49 ± 1.00 |
| Total WMH | 3,248.26 ± 4,949.17 | 3,223.54 ± 4,417.96 | 3,480.23 ± 6,206.83 | 3,060.40 ± 3,829.60 | 3,291.34 ± 5,286.51 |
| B. FLAIR-derived WMH population (N = 619) |  |  |  |  |  |
| N | 619 | 263 | 100 | 83 | 173 |
| Age (years) | 68.37 ± 8.28 | 69.72 ± 7.43 | 68.71 ± 8.26 | 65.33 ± 9.55 | 67.58 ± 8.46 |
| Education (years) | 15.33 ± 3.00 | 15.13 ± 2.79 | 15.93 ± 3.55 | 15.25 ± 2.93 | 15.34 ± 2.99 |
| MoCA | 26.59 ± 3.11 | 27.64 ± 1.73 | 27.53 ± 1.79 | 25.74 ± 4.24 | 24.75 ± 3.80 |
| TMT-A (second) | 36.81 ± 15.92 | 33.27 ± 10.21 | 33.22 ± 10.70 | 38.87 ± 16.91 | 44.03 ± 22.34 |
| TMT-B (second) | 87.10 ± 58.24 | 73.65 ± 26.38 | 71.27 ± 24.06 | 88.62 ± 62.44 | 119.15 ± 89.78 |
| TMT-B/A | 2.38 ± 0.89 | 2.30 ± 0.74 | 2.23 ± 0.61 | 2.32 ± 0.98 | 2.66 ± 1.15 |
| Total WMH | 12,201.42 ± 11,169.80 | 10,905.05 ± 8,762.34 | 11,956.82 ± 10,932.33 | 11,277.86 ± 8,805.31 | 14,756.69 ± 14,696.60 |

Values are presented as mean ± standard deviation or number of participants (n). Cognitive scores and total WMH volumes are presented in their original, untransformed units. HC: healthy control; PD: Parkinson’s disease; WMH: white matter hyperintensities; FLAIR: fluid-attenuated inversion recovery; MoCA: Montreal Cognitive Assessment; TMT: Trail Making Test. Outcome-specific sample sizes are provided in Supplementary Tables S4 and S5.

### 3.2. Diagnosis and sex differences in WMH burden

#### 3.2.1. Diagnostic differences in WMH burden (based on Model 1.a)

In T1-derived analyses, no significant diagnostic differences were observed for total (β = 0.077, 95% CI [−0.029, 0.183], p = 0.153) or lobar WMH burden following multiple-comparison correction. In contrast, FLAIR-derived analyses revealed greater total WMH burden in individuals with PD compared with HC participants (β = 0.328, 95% CI [0.162, 0.494], p < 0.001), with significant differences observed across all lobar WMH measurements (all FDR q <0.01; Table 2, Figure 1A and 1C).

**Figure 1.**
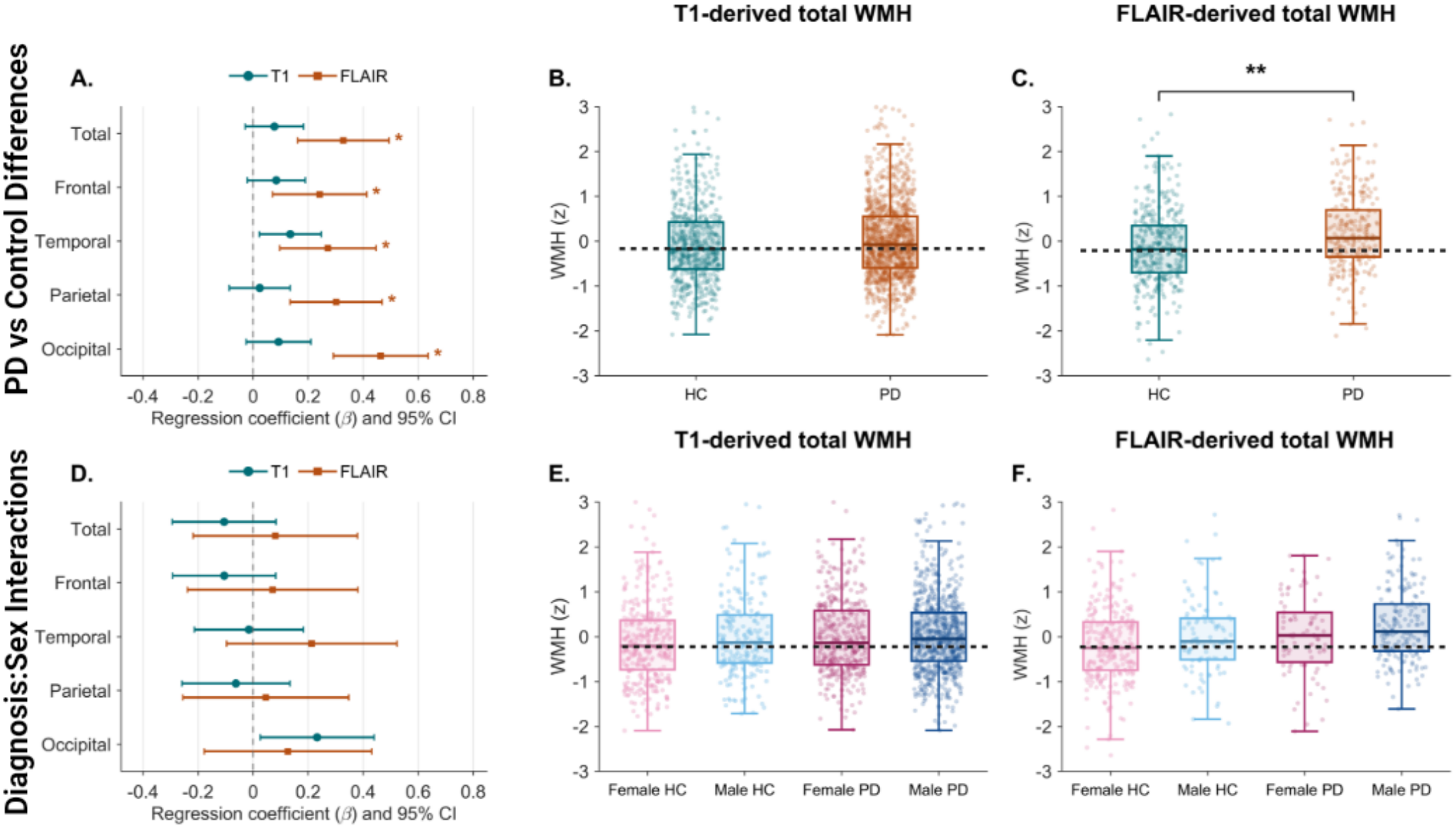
Diagnostic differences and diagnosis-by-sex interactions in total and bilateral lobar WMH burden. Estimated regression coefficients and 95% confidence intervals for diagnostic differences (A; Model 1.a) and diagnosis-by-sex interactions (D; Model 1.b). Boxplots illustrate covariate-adjusted total WMH burden by diagnosis (B-C) and diagnosis–sex group (E-F) for T1-derived (B,E) and FLAIR-derived (C,F) measurement. Boxes represent interquartile ranges, central lines represent medians, and points represent individual participants. All models were adjusted for age and cohort. In panels A and D, asterisks indicate statistical significance (unadjusted p < 0.05 for total WMH and FDR-adjusted q < 0.05 for bilateral lobar WMH). In panels B, C, E, and F, * indicates p < 0.05 and ** indicates p < 0.005.

**Table 2.** Diagnostic differences and diagnosis-by-sex interactions in total and lobar WMH burden.

| **WMH Burden** | **Model 1.a: Diagnosis** |  | **Model 1.b: Diagnosis:Sex** |  |
|  | T1 (N = 1,728) | FLAIR (N = 619) | T1 (N = 1,728) | FLAIR (N = 619) |
|  | β (p/q) | β (p/q) | β (p/q) | β (p/q) |
|---|---|---|---|---|
| **Total WMH** | 0.077 (0.153) | **0.328 (<0.001)** | −0.105 (0.273) | 0.081 (0.597) |
| **Lobar WMH (bilateral)** |  |  |  |  |
| **Frontal** | 0.084 (0.164) | **0.242 (0.006)** | −0.105 (0.543) | 0.071 (0.764) |
| **Parietal** | 0.024 (0.668) | **0.302 (<0.001)** | −0.063 (0.710) | 0.046 (0.764) |
| **Temporal** | 0.135 (0.074) | **0.272 (0.003)** | −0.015 (0.880) | 0.213 (0.709) |
| **Occipital** | 0.092 (0.164) | **0.464 (<0.001)** | 0.233 (0.111) | 0.127 (0.764) |

Values represent standardized regression coefficients (β), with unadjusted p-values for total WMH and Benjamini–Hochberg FDR-adjusted q-values for bilateral lobar WMH. Bold values indicate statistical significance (p or q < 0.05). All models were adjusted for age and cohort. HC participants and females served as reference categories where applicable. WMH: white matter hyperintensities; FLAIR: fluid-attenuated inversion recovery.

#### 3.2.2. Diagnosis-dependent sex differences in WMH burden (based on Model 1.b)

No significant interactions between diagnosis and sex were observed for total WMH burden in either T1-derived (β = −0.105, 95% CI [−0.294, 0.083], p = 0.273) or FLAIR-derived analyses (β = 0.081, 95% CI [−0.218, 0.379], p = 0.597). Similarly, corresponding lobar interactions did not survive correction for multiple comparisons in WMH burden derived from either imaging modality. The estimated diagnosis:sex interactions are summarized in Table 2 and illustrated in Figures 1D-F. Corresponding results from the T1-FLAIR paired imaging population are presented in Supplementary Table S6 and Supplementary Figure S1.

### 3.3. Diagnosis-dependent WMH-cognition associations (Model 2)

Following comparisons for diagnostic differences in WMH burden, we next investigated whether WMH-cognition associations differed between PD and HC participants. For global cognitive performance, significant interactions between WMH and diagnosis were observed across both imaging modalities after accounting for age, sex, and education (Figure 2). For total WMH burden, significant interactions were observed in both T1-derived (β = −0.166, 95% CI [−0.261, −0.072], Holm-adjusted p = 0.0011) and FLAIR-derived analyses (β = −0.442, 95% CI [−0.609, −0.276], Holm-adjusted p < 0.001). Lobar analyses revealed consistent frontal, temporal, and parietal involvement across both imaging modalities, with additional occipital involvement in FLAIR-derived analyses. The negative interaction coefficients indicated more negative associations between WMH burden and MoCA performance in individuals with PD compared with HC participants (Table 3A).

**Figure 2.**
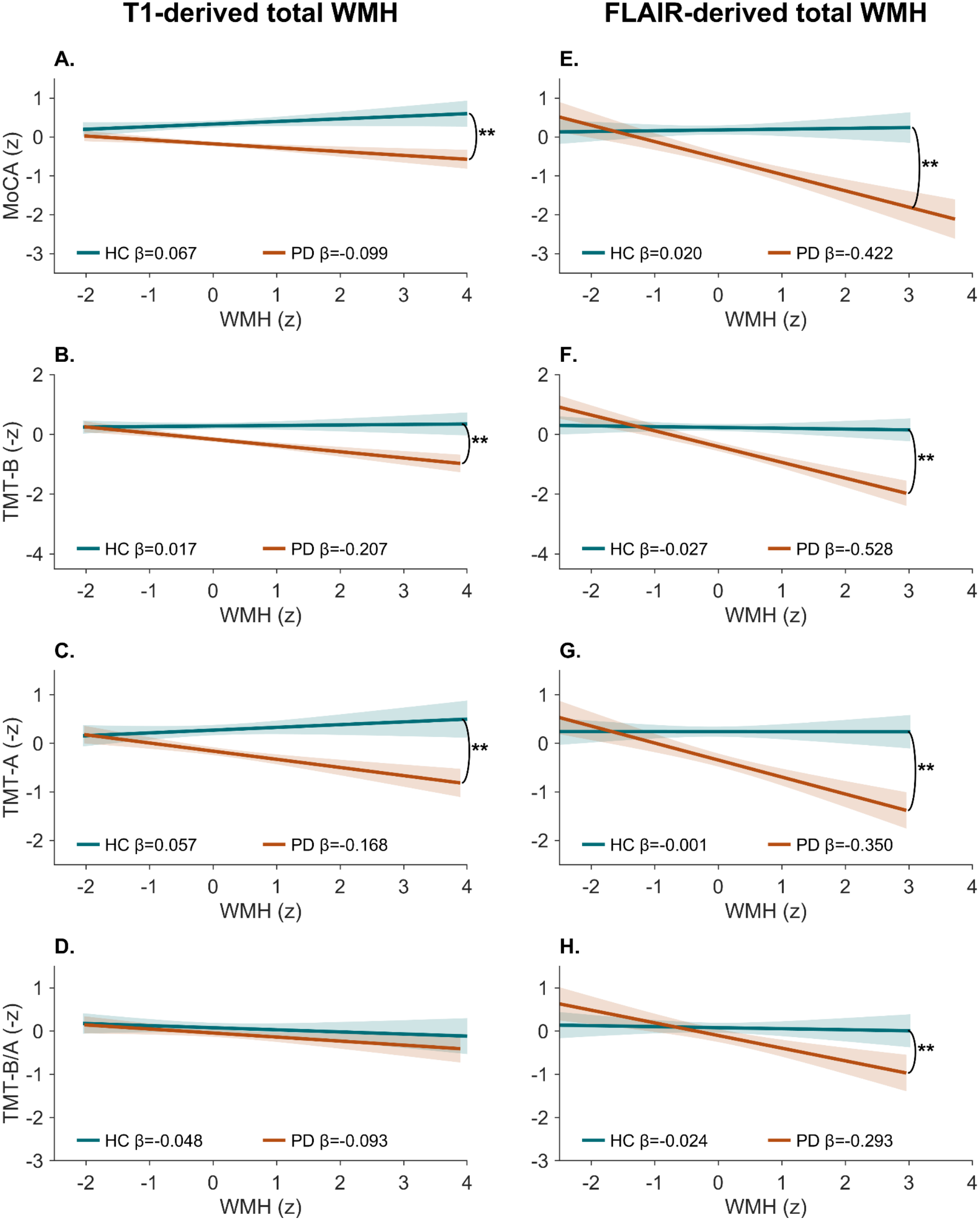
Diagnosis-dependent associations between total WMH burden and cognitive performance. Model-estimated associations between total WMH burden and performance on the MoCA (A, E), TMT-B (B, F), TMT-A (C, G), and TMT-B/A (D, H) are presented separately for healthy control (HC) and participants with Parkinson’s Disease (PD) using T1-derived (A-D) and FLAIR-derived (E-H) WMH measurements. Analyses were performed in the full modality-specific populations using Model 2, including the WMH:diagnosis interaction adjusting for age, sex, education, and cohort. Shaded bands represent 95% confidence intervals for estimated mean cognitive performance. TMT-A, TMT-B, and TMT-B/A z-scores were sign-reversed so that higher values consistently indicate better cognitive performance across all measures. Asterisks indicate the statistical significance of the WMH:diagnosis interaction following Holm–Bonferroni correction (* p < 0.05; ** p < 0.005).

**Table 3.** Diagnosis- and sex-dependent associations between WMH burden and cognitive performance.

| **Modality** | **Cognitive measure** | **N** | **Total WMH** | **Frontal** | **Parietal** | **Temporal** | **Occipital** |
|---|---|---|---|---|---|---|---|
| **A. WMH:Diagnosis interaction (Model 2)** |  |  |  |  |  |  |  |
| T1 | MoCA | 1,666 | **−0.166 (0.001)** | **−0.147 (0.008)** | **−0.169 (0.002)** | **−0.108 (0.045)** | −0.099 (0.066) |
|  | TMT-A | 1,074 | **−0.225 (<0.001)** | **−0.203 (0.002)** | **−0.219 (0.001)** | **−0.126 (0.047)** | **−0.139 (0.045)** |
|  | TMT-B | 1,056 | **−0.225 (<0.001)** | **−0.251 (<0.001)** | **−0.152 (0.024)** | −0.083 (0.197) | −0.070 (0.299) |
|  | TMT-B/A | 1,054 | −0.045 (0.471) | −0.107 (0.130) | 0.031 (0.622) | 0.060 (0.360) | 0.062 (0.360) |
| FLAIR | MoCA | 590 | **−0.442 (<0.001)** | **−0.366 (<0.001)** | **−0.461 (<0.001)** | **−0.425 (<0.001)** | **−0.377 (<0.001)** |
|  | TMT-A | 577 | **−0.350 (<0.001)** | **−0.315 (<0.001)** | **−0.361 (<0.001)** | **−0.318 (<0.001)** | **−0.234 (0.007)** |
|  | TMT-B | 573 | **−0.501 (<0.001)** | **−0.457 (<0.001)** | **−0.478 (<0.001)** | **−0.447 (<0.001)** | **−0.443 (<0.001)** |
|  | TMT-B/A | 572 | **−0.270 (0.002)** | **−0.225 (0.007)** | **−0.256 (0.003)** | **−0.260 (0.003)** | **−0.324 (<0.001)** |
| **B. WMH:Diagnosis:Sex interaction (Model 3)** |  |  |  |  |  |  |  |
| T1 | MoCA | 1,666 | −0.062 (0.529) | −0.087 (0.439) | −0.004 (0.964) | −0.089 (0.439) | −0.080 (0.449) |
|  | TMT-A | 1,074 | **−0.291 (0.046)** | **−0.348 (0.027)** | −0.158 (0.340) | −0.128 (0.415) | −0.113 (0.439) |
|  | TMT-B | 1,056 | **−0.500 (<0.001)** | **−0.525 (<0.001)** | **−0.390 (0.011)** | **−0.325 (0.028)** | −0.244 (0.112) |
|  | TMT-B/A | 1,054 | **−0.297 (0.047)** | −0.282 (0.101) | −0.278 (0.101) | −0.228 (0.157) | −0.146 (0.415) |
| FLAIR | MoCA | 590 | −0.065 (0.720) | −0.100 (0.669) | −0.079 (0.703) | −0.011 (0.953) | −0.195 (0.407) |
|  | TMT-A | 577 | **−0.455 (0.013)** | **−0.490 (0.007)** | **−0.406 (0.028)** | −0.343 (0.057) | −0.369 (0.057) |
|  | TMT-B | 573 | **−0.755 (<0.001)** | **−0.724 (<0.001)** | **−0.732 (<0.001)** | **−0.593 (0.007)** | **−0.627 (0.007)** |
|  | TMT-B/A | 572 | **−0.435 (0.031)** | −0.371 (0.057) | **−0.415 (0.047)** | −0.402 (0.055) | −0.438 (0.055) |

Values represent standardized interaction coefficients (β), with Holm-adjusted p-values for total WMH and Benjamini–Hochberg FDR-adjusted q-values for bilateral lobar WMH in parentheses. **Bold values indicate statistical significance following multiple-comparison correction**. Models included age, education, cohort, and the corresponding lower-order terms. Higher standardized cognitive scores indicate better cognitive performance. WMH: white matter hyperintensities; FLAIR: fluid-attenuated inversion recovery; MoCA: Montreal Cognitive Assessment; TMT: Trail Making Test.

Diagnosis-dependent associations between WMH and cognition were also observed for TMT-A and TMT-B performance (Figure 2). Significant interactions involving total WMH burden were observed across both modalities for TMT-A (T1: β = −0.225; FLAIR: β = −0.350) and TMT-B (T1: β = −0.225; FLAIR: β = −0.501), with all interactions surviving Holm correction (Holm-adjusted p < 0.001). For TMT-A, significant interactions were observed across all four lobar WMH measurements in both imaging modalities. For TMT-B, significant interactions involved frontal and parietal WMH in T1-derived analyses and all four lobar WMH measurements in FLAIR-derived analyses. For TMT-B/A, significant interaction between WMH and diagnosis involving total WMH burden were observed in FLAIR-derived analyses (β = −0.270, Holm-adjusted p = 0.002). Corresponding total WMH interactions were not significant in T1-derived analyses (β = −0.045, Holm-adjusted p = 0.471). At the lobar level, significant interactions were observed across all four lobar WMH measurements in FLAIR-derived analyses (Table 3A).

### 3.4. Diagnosis-dependent sex differences in WMH-cognition associations (Model 3)

We subsequently examined whether the diagnosis-dependent WMH–cognition associations varied according to sex (Figures 3 and 4 for T1- and FLAIR-derived measures, respectively). Significant three-way interaction between WMH, diagnosis, and sex were observed for TMT-B performance across both imaging modalities. In T1-derived analyses, TMT-B performance was associated with a significant three-way interactions for total, frontal, parietal, and temporal WMH measurements, including total WMH burden (β = −0.500, 95% CI [−0.735, −0.265], Holm-adjusted p < 0.001). Similarly, corresponding FLAIR-derived analyses revealed significant three-way interactions across total and all regional WMH measurements (total WMH: β = −0.755, 95% CI [−1.102, −0.409], Holm-adjusted p < 0.001) (Table 3B). Males with PD exhibited the most negative estimated associations between total WMH burden and TMT-B performance across both imaging modalities. The estimated slopes among males with PD were −0.365 (95% CI [−0.456, −0.274], nominal p < 0.001) and −0.740 (95% CI [−0.902, −0.577], p < 0.001) in T1- and FLAIR-derived analyses, respectively.

**Figure 3.**
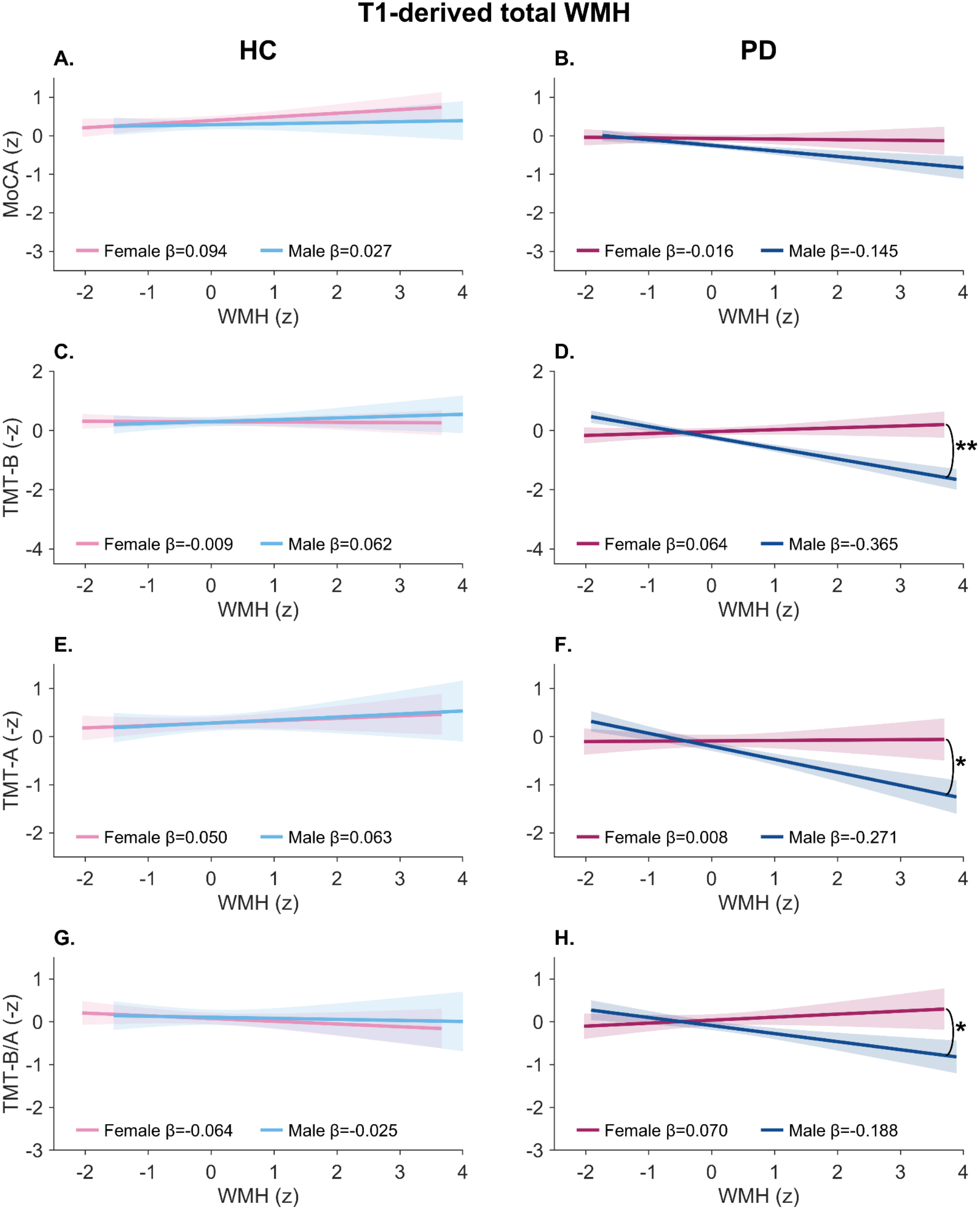
T1-derived diagnosis-dependent WMH–cognition associations and their modification by sex. Model-estimated associations between T1-derived total WMH burden and performance on the MoCA (A,B), TMT-B (C,D), TMT-A (E,F), and TMT-B/A (G,H) are presented separately for females and males in healthy controls (HC; A, C, E, G) and participants with Parkinson’s disease (PD;B, D, F, H). Analyses were performed in the full T1 imaging sample using Model 3, including the full WMH:diagnosis:sex interaction and adjustment for age, education, and cohort. Shaded bands represent 95% confidence intervals for estimated mean cognitive performance. TMT-A, TMT-B, and TMT-B/A z-scores were sign-reversed so that higher values indicate better cognitive performance across all measures. Asterisks indicate the statistical significance of the WMH:diagnosis:sex interaction following Holm–Bonferroni correction (* p < 0.05; ** p < 0.005).

**Figure 4.**
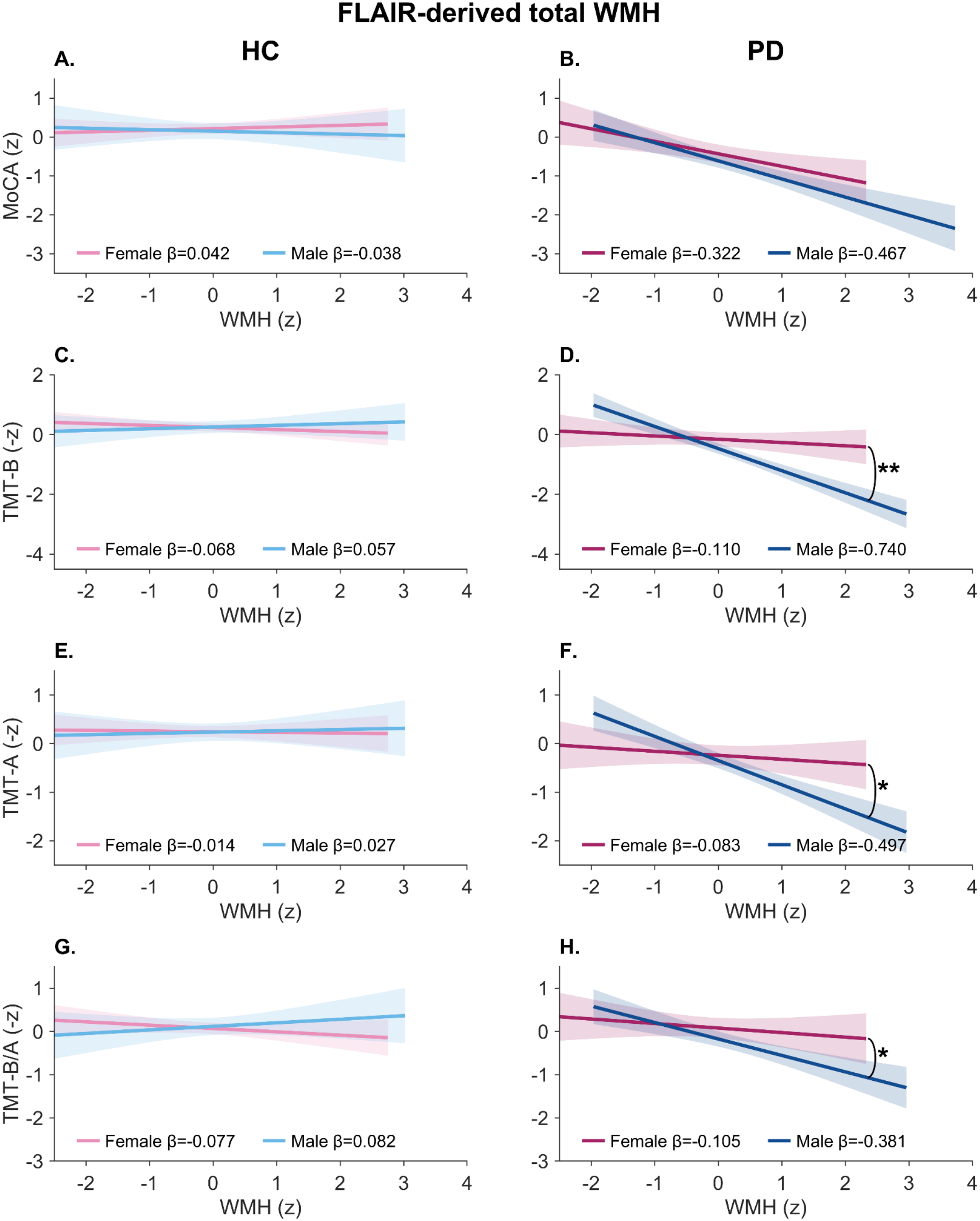
FLAIR-derived diagnosis-dependent WMH–cognition associations and their modification by sex. Model-estimated associations between FLAIR-derived total WMH burden and performance on the MoCA (A,B), TMT-B (C,D), TMT-A (E,F), and TMT-B/A (G,H) are presented separately for females and males in healthy controls (HC; A, C, E, G) and participants with Parkinson’s disease (PD;B, D, F, H). Analyses were performed in the full FLAIR imaging sample using Model 3, including the full WMH:diagnosis:sex interaction and adjustment for age, education, and cohort. Shaded bands represent 95% confidence intervals for estimated mean cognitive performance. TMT-A, TMT-B, and TMT-B/A z-scores were sign-reversed so that higher values indicate better cognitive performance across all measures. Asterisks indicate the statistical significance of the WMH:diagnosis:sex interaction following Holm–Bonferroni correction (* p < 0.05; ** p < 0.005).

Significant three-way interactions involving total WMH burden were also observed for TMT-A (T1: β = −0.291, Holm-adjusted p = 0.046; FLAIR: β = −0.455, Holm-adjusted p = 0.013) and TMT-B/A performance (T1: β = −0.297, Holm-adjusted p = 0.047; FLAIR: β = −0.435, Holm-adjusted p = 0.031) across both imaging modalities. At the lobar level, significant interactions for TMT-A involved frontal WMH in both modalities and parietal WMH in FLAIR-derived analyses. For TMT-B/A, a significant lobar interaction was observed for parietal WMH in FLAIR-derived analyses. No significant three-way interactions were observed for MoCA following multiple comparisons correction in either imaging modality (Table 3B).

### 3.5. Sensitivity analyses

Detailed results following the exclusion of extreme cognitive observations are presented in Supplementary Tables S7–S8 and Supplementary Figure S2-S4, and results from the T1-FLAIR paired imaging population are presented in Supplementary Tables S9–S10 and Supplementary Figure S5-S7. The diagnosis-dependent associations between total WMH burden and MoCA performance and the three-way WMH, diagnosis, and sex interactions for TMT-B involving total and bilateral frontal WMH remained significant across both imaging modalities following exclusion of extreme cognitive observations and restriction to the T1w-FLAIR paired imaging population. However, the magnitude of the WMH–TMT-B interaction coefficients was reduced following the exclusion of extreme observations, and the three-way interactions for TMT-A and TMT-B/A were no longer significant. Furthermore, consistent with the main analyses, males with PD exhibited the most negative estimated total WMH–TMT-B slopes.

## 4. Discussion

In the present multicohort study, we investigated diagnostic group differences in WMH burden and WMH–cognition associations between PD and healthy controls, and whether these differences varied between sexes. Greater WMH burden was observed in individuals with PD in FLAIR-derived analyses, however, the interaction between diagnosis and sex was not statistically significant, suggesting there was no evidence of PD-specific sex differences in WMH burden. WMH burden exhibited a more negative impact on global cognition, processing speed, and executive-related performance (as measured by MoCA, TMT-A, and TMT-B, respectively) in individuals with PD compared with HC participants. Furthermore, sex modified the diagnosis-dependent associations between WMH burden and executive function performance, and males with PD showed the most negative impact of WMH on the executive function.

Previous meta-analyses have reported inconsistent findings regarding WMH burden in PD, with earlier evidence indicating no significant diagnostic differences and a more recent meta-analysis reporting greater WMH burden in PD [9,10]. In the present study, greater total and regional WMH burden was observed in individuals with PD in FLAIR-derived analyses, whereas corresponding diagnostic differences were not significant in the full T1-derived population. Differences in cohort composition and the measurement characteristics of the two imaging modalities may contribute to these discrepancies. Notably, the two imaging populations differed in several aspects with the FLAIR population being older (68.37 vs. 64.79 years) and including a higher proportion of females (55.9% vs. 43.6%) and healthy controls (58.6% vs. 33.3%), while the T1-derived population which included the PPMI cohort, primarily comprising individuals with early-stage PD. Given that significant differences with similar effect sizes were also observed based on T1-derived WMHs in the T1-FLAIR paired imaging subset (Supplementary Materials), differences between the two populations are likely deriving these findings. Cerebrovascular pathology frequently coexists with PD-related neurodegeneration [2,10], and vascular risk factors have been associated with greater WMH burden in PD [8,19], which further support our results showing cerebrovascular pathology as a concomitant feature of PD.

Sex differences in WMH burden have previously been documented in aging and neurodegenerative populations [17,26,27,45–48]. Although greater WMH burden has been reported among postmenopausal females in some populations [26], consistent with our findings, a previous study in the CCNA as well as others have reported lower WMH burden in females [17,49]. Sex differences in vascular risk profiles and menopause-related factors may contribute to these heterogeneous findings [26,45]. However, in the present study, no significant interaction between diagnosis and sex were observed for total or bilateral lobar WMH burden suggesting similar PD related burden of WMH across sexes.

Greater WMH burden has previously been associated with poorer global cognition, attention, and executive function in PD [3,11,12,18,19]. In our recent longitudinal investigation in PPMI, greater WMH burden was already evident in individuals with early-stage PD who subsequently experienced cognitive decline, despite an absence of accelerated WMH accumulation [15]. These findings suggest that pre-existing cerebrovascular pathology may interact with PD pathology and contribute to cognitive vulnerability in PD. The present findings extend these observations by demonstrating a more negative association between WMH and global cognition (as measured by MoCA) in individuals with PD compared with HC participants. This finding remained consistent across imaging modalities used to derive WMH and was present in total WMH as well as, bilateral frontal, parietal, and temporal WMH burden.

Beyond global cognition, diagnosis-dependent WMH–cognition associations were also observed for TMT-A and TMT-B test performances, highlighting the cognitive relevance of WMH in PD in processing speed, attention, and executive control domains. Given previous evidence of sex differences in cognitive performance and trajectories in PD, including poorer performance in selected cognitive domains and a greater likelihood of cognitive impairment among males, [20–22,24,25,50] we further examined whether WMH–cognition associations varied according to sex. Although diagnosis-dependent WMH–MoCA associations were observed, no significant interactions were observed for sex with WMH and diagnosis in relation to global cognition. In contrast, the strongest and most consistent diagnosis-dependent sex differences in WMH-associated cognitive performance were observed for executive function (i.e., TMT-B performance), where males with PD exhibited the most negative impact of WMH burden on TMT-B results among the four diagnosis-sex groups (consistent across imaging modalities and sensitivity analyses).

At the regional level, bilateral frontal WMHs exhibited particularly consistent diagnosis-dependent sex differences in their associations with executive function. Previous studies have reported greater executive function impairment and slower processing speed in males with PD [20,21,51]. A meta-analysis of cognitive performance in non-demented PD identified greater frontal executive deficits in males than females relative to controls [50]. Our findings further extend these observations by identifying diagnosis-dependent sex differences in the associations between WMH burden and executive-related cognitive performance. The interpretation of these findings should nevertheless consider the multidimensional nature of TMT-B performance, which involves executive control, processing speed, visual scanning, and visuomotor coordination [34]. Although the involvement of bilateral frontal WMH is consistent with previous evidence linking frontal white matter pathology to executive dysfunction in PD [12,18,52], the contribution of motor and processing speed impairments to the observed associations cannot be excluded. Our finding of a significant PD-specific sex-related WMH impact (as examined through a three-way interaction) observed for TMT-B/A in the primary analyses point to this specificity, however, these findings were less consistent in our sensitivity analyses and need future confirmations.

Notably, significant sex-differences in cognitive associations were observed despite the absence of significant interaction of diagnosis and sex for the WMH burden itself. This pattern raises the possibility that differences in WMH-associated cognitive performance may reflect differences in neural vulnerability and interaction with PD pathology rather than lesion burden alone. Interestingly, a previous investigation in Alzheimer’s disease populations reported more negative WMH–cognition associations in females despite relatively small sex differences in WMH burden [45]. These contrasting observations suggest that sex-related WMH-associated cognitive vulnerability may vary across neurodegenerative conditions and show interactions with disease specific neuropathology and their corresponding sex-specific patterns [53–55]. In the broader context of vascular contributions to cognitive impairment and dementia [1], these findings highlight the importance of considering the underlying neurodegenerative condition, sex, and cognitive domain when characterizing the cognitive correlates of cerebrovascular pathology beyond its gross burden.

Notable strengths of this study include the use of a large harmonized multicohort dataset, the complementary use of T1- and FLAIR-derived WMH measurements, and the assessment of total and regional WMH burden. The image processing pipelines used have been designed and extensively validated for use in multi-center datasets, and allow for consistent quantification of WMHs using both T1- and FLAIR images [38,56]. Furthermore, the CCNA, QPN, and CIMA-Q cohorts use consistent harmonized imaging protocols, facilitating their aggregation and allowing us to achieve sufficiently large sample sizes to enable investigation of three-way interactions with enough statistical power for medium effect sizes. Examining diagnosis-dependent sex differences in WMH burden and its cognitive associations allowed us to distinguish differences in lesion burden from differences in WMH-cognition associations. Sensitivity analyses supported the consistency of the principal findings, while highlighting some associations involving timed cognitive measures (as is the case for TMT tests) were more sensitive to extreme observations.

Several limitations should be considered. The cross-sectional design of the CCNA and QPN precluded examining longitudinal imaging and cognitive performance changes. As previously discussed, differences in sample size and cohort composition (e.g., disease stage) may also have influenced modality-specific findings. Furthermore, the diagnosis-dependent associations involving total WMH and TMT-A and TMT-B performance were sensitive to extreme cognitive observations in the T1-derived population, whereas the corresponding FLAIR-derived associations remained consistently significant. The PD-specific sex differences for WMH association with executive function (i.e., TMT-B performance) also remained consistent across modalities and sensitivity analysis. The limited overlapping cognitive battery across cohorts also restricted the characterization of specific cognitive domains, and the available timed cognitive measures (i.e., TMT-A and TMT-B tests) may reflect motor and visuomotor performance in addition to cognition. Vascular risk factors and medication status were not directly accounted for since these measures were not consistently available across the contributing cohorts. Finally, WMH are not specific to a single pathological process, and regional analyses do not establish associations independent of overall WMH burden. Future longitudinal and multimodal studies are needed to clarify the mechanisms underlying WMH-associated cognitive vulnerability in PD.

## 5. Conclusions

The present findings highlight the importance of distinguishing WMH burden differences from WMH-associated cognitive vulnerability in PD. Although no significant interaction between diagnosis and sex were observed for WMH burden, diagnosis-dependent sex differences in WMH-associated cognitive performance were evident, particularly for executive function domain. Males with PD exhibited the most negative impact of total WMH burden on TMT-B performance, with consistent frontal lobe involvement in these diagnosis-dependent sex differences. These findings underscore the importance of considering diagnosis, sex, and cognitive domain when investigating vascular contributions to cognitive impairment in neurodegenerative diseases.

## Ethics statement

The present study represents a secondary analysis of data obtained from four observational cohorts: CCNA, CIMA-Q, QPN, and PPMI. The original studies received approval from their respective research ethics committees and were conducted in accordance with applicable ethical standards.

## Acknowledgments

The authors gratefully acknowledge the participants, investigators, research personnel, and contributing institutions of the Canadian Consortium on Neurodegeneration in Aging (CCNA), the Consortium for the Early Identification of Alzheimer’s Disease–Quebec (CIMA-Q), the Quebec Parkinson Network (QPN), and the Parkinson’s Precision Medicine Initiative (PPMI). The CCNA is supported by the Canadian Institute of Health Research (CIHR) and several funding partners. CIMA-Q has received support from the Fonds de recherche du Quebec-Sante (FRQS)-Pfizer Innovation Program (grant 27239), FRQ cohort funds, the Quebec Network for Research on Aging (RQRV), the Fondation Famille Lemaire, and the Foundation Courtois. The QPN was supported by the FRQS (grant 267137)

## Data Availability

Data used in the preparation of this manuscript were obtained from the CCNA COMPASS-ND, CIMA-Q, QPN, and PPMI cohorts. PPMI data are available through the PPMI database (https://www.ppmi-info.org/access-data-specimens/download-data). Data from CCNA, CIMA-Q, and QPN may be requested through their respective data access procedures, subject to the applicable institutional approvals and data-sharing agreements.

